# Spatial clustering of late-stage lung cancer in Tennessee counties: roles of smoking and indoor radon

**DOI:** 10.64898/2026.12.06.26369793

**Authors:** Moumita Das, David L Schwartz, Robert L Davis, Csaba Varga

## Abstract

**Background:** Lung and bronchus cancer is a major public health burden, and Tennessee’s burden is high. County-level patterns and their behavioral, environmental, and socioeconomic correlates are incompletely characterized.

**Objective:** To characterize county-level variation in age-adjusted incidence rates (AAIR) of late-stage invasive lung and bronchus cancer in Tennessee, 2018-2022, and its associations with smoking prevalence, indoor radon concentration, rural-urban status, and social vulnerability.

**Methods:** This ecological study covered all 95 Tennessee counties and used the county-specific AAIR of late-stage (regional or distant) invasive lung and bronchus cancer for 2018-2022 as the outcome. Spatial clustering was assessed with global and local Moran’s I and Getis-Ord Gi*. Associations with smoking prevalence, indoor radon, rural-urban status, and social vulnerability were estimated with an inverse-variance weighted spatial error model (SEM); sensitivity analyses varied weighting, spatial weights, and county exclusion.

**Results:** Mean AAIR was 49.38 per 100,000 per year (range 24.4-80.1), with significant clustering (Moran’s I = 0.188). Campbell, Claiborne, Grainger, and Union counties were high-incidence clusters and hot spots; Carter and Davidson were low-incidence clusters and cold spots. In the SEM, which fit better than weighted least squares and left no residual spatial autocorrelation, smoking prevalence (β = 3.34; 95% CI, 2.48-4.19) and indoor radon (β = 2.38; 95% CI, 0.77-3.98) were positively associated with incidence and remained positive in all sensitivity analyses. SVI Theme 1 (socioeconomic vulnerability) was inversely associated (β = - 11.10; 95% CI, −20.44 to −1.76), but this was not robust: it was near zero without weights, reversed sign without smoking prevalence (r = 0.75 with Theme 1), and attenuated when high-weight urban counties were excluded. Rural-urban status and other SVI themes were not significant.

**Conclusions:** Late-stage lung and bronchus cancer incidence was geographically clustered across Tennessee. County-level smoking prevalence and indoor radon concentration were consistently associated with higher incidence, whereas the inverse SVI Theme 1 association was not robust and should not be read as protective. These ecological patterns may help prioritize tobacco-control and radon testing and mitigation.

## Introduction

Lung and bronchus cancer poses a major public health burden in the United States, with geographic variation in incidence reflecting the unequal distribution of behavioral, environmental, socioeconomic, and geographic risk factors [1]. Tennessee has a high lung cancer burden, with the incidence rate and the mortality rate being 65.7 per 100,000 (2019-2023) and 42.2 per 100,000 (2020-2024), respectively [2], underscoring the need to identify determinants of geographic variation within the state and to distinguish the contributions of established risk factors from broader community conditions [3]. Cigarette smoking is the predominant modifiable cause of lung cancer, constituting 85-90% of total cases and accounting for a substantial proportion of preventable cancer cases and deaths [4,5]. In a previous U.S. study on the modifiable cancer risk factors, smoking accounted for a larger proportion of cancer cases and deaths than any other evaluated exposure, and lung cancer represented the greatest number of cases and deaths attributable to the factors examined [6].

Radon is a naturally occurring radioactive gas generated by the decay of uranium in soil, rock and water [7]. It can enter buildings and accumulate in indoor air, where inhalation of its radioactive progeny exposes pulmonary tissue to alpha radiation. Evidence linking residential radon exposure to lung cancer is supported by previous US studies [8]. In addition, a synthesis of 13 European case-control studies found a positive exposure-response relationship between residential radon concentration and lung cancer risk [9]. Because the absolute burden associated with radon is greater among people who smoke, geographic areas characterized by both elevated radon exposure and high smoking prevalence may carry a disproportionate lung cancer burden. Community-level lung cancer patterns may also be influenced by social and structural conditions. The Centers for Disease Control and Prevention (CDC) / Agency for Toxic Substances and Disease Registry (ATSDR) Social Vulnerability Index (SVI) characterizes socioeconomic and demographic conditions that influence communities’ capacity to anticipate, withstand, and recover from adverse events [10]. Although originally developed for disaster preparedness, the SVI can be used to assess place-based health disparities [11]. A recent analysis of 3,132 U.S. counties reported that counties with greater social vulnerability had higher lung cancer incidence and mortality, highlighting the potential relevance of socioeconomic status, household composition and disability, racial and ethnic minority status and language, and housing and transportation conditions to the geographic distribution of cancer outcomes. These associations may reflect differences in smoking prevalence, residential and occupational exposures, housing quality, healthcare access, screening, and other contextual determinants [12]. However, because social vulnerability could be correlated with behavioral and environmental exposures, its independent relationship with lung cancer incidence requires multivariable evaluation.

Recent ecological research has demonstrated the value of integrating environmental, sociodemographic, and lifestyle factors when examining lung cancer incidence at county-level across the U.S. in relation to indoor radon, environmental radiation, PM₂.₅, and contextual characteristics [13]. Their findings emphasized that radon-associated cancer patterns should be evaluated within a broader multi-exposure framework rather than by treating environmental exposures in isolation. Nevertheless, national analyses may obscure variation within states, where counties share regulatory, surveillance, and healthcare contexts but differ substantially in smoking prevalence, residential radon, social vulnerability, and rurality.

Lung cancer incidence and its determinants are also inherently spatial [14]. Neighboring counties may share geological characteristics, housing conditions, smoking patterns, socioeconomic environments, healthcare access, and unmeasured regional influences. Consequently, county-level observations may not satisfy the independence assumptions of conventional regression models. Spatial clustering should therefore be evaluated explicitly, and residual spatial dependence should be modeled when present. In addition, county-specific age-adjusted incidence rates (AAIRs) vary in statistical precision because of differences in population size and case counts. Combining inverse-variance weighting of county-level AAIRs with spatial regression can reduce the influence of imprecise rates while accounting for geographic dependence that might otherwise affect coefficient estimates and statistical inference.

Within-state variation in late-stage lung and bronchus cancer incidence, and its relationship to behavioral, environmental, and community conditions, remains incompletely characterized, and national analyses may obscure it. This study therefore had three aims: (1) to describe county-level variation in age-adjusted incidence rates (AAIRs) of late-stage invasive lung and bronchus cancer across Tennessee; (2) to identify geographic clustering and localized areas of elevated or reduced incidence using global and local spatial statistics; and (3) to examine associations with county-level cigarette smoking prevalence, indoor radon concentration, social vulnerability, and rural-urban status using inverse-variance weighted regression and spatial error modeling, which account for differences in incidence-rate precision and residual spatial dependence. By integrating established behavioral and environmental risk factors with measures of community vulnerability and spatial structure, this analysis contributes county-level evidence on the factors most strongly associated with the geographic distribution of late-stage lung cancer incidence in Tennessee.

## Materials and methods

### Study design and data sources

A county-level ecological study of spatial variation in late-stage invasive lung and bronchus cancer incidence across Tennessee and its associations with smoking prevalence, indoor radon exposure, social vulnerability, and rural-urban status was conducted. The primary outcome was the county-specific age-adjusted incidence rate (AAIR) of late-stage invasive lung and bronchus cancer per 100,000 population during 2018-2022. Late-stage disease was defined according to State Cancer Profiles and Surveillance, Epidemiology, and End Results (SEER) criteria as lung and bronchus cancers diagnosed as regional or distant. Only invasive cancers classified as malignant according to the International Classification of Diseases for Oncology, Third Edition (ICD-O-3), were included. Rates were age-adjusted to the 2000 U.S. standard population using 19 age groups, consistent with NPCR methodology. Incidence rates were calculated using SEER*Stat, with denominator populations based on U.S. Census population estimates modified by the National Cancer Institute. Cancer incidence data were obtained from the National Program of Cancer Registries (NPCR) SEER*Stat database based on the 2024 submission. [15–19].

County-level age-adjusted current cigarette smoking prevalence among adults aged 18 years or older was obtained from the CDC PLACES (Population Level Analysis and Community Estimates) 2025 release. PLACES generates small-area estimates using multilevel regression and poststratification based on Behavioral Risk Factor Surveillance System, U.S. Census, and American Community Survey data [20].

County-level indoor radon data were obtained from the CDC Environmental Public Health Tracking Network. The radon measure was the median pre-mitigation indoor radon concentration, expressed in picocuries per liter (pCi/L), among tested buildings during 2008-2017 [21]. This is a county-level summary of indoor radon concentrations in tested buildings, not a measure of individual exposure; hereafter, radon refers to this measure.

Social vulnerability was characterized using the 2020 CDC/ATSDR Social Vulnerability Index (SVI), derived from 2016-2020 American Community Survey 5-year estimates. Four county-level theme-specific percentile rankings were included: Theme 1 (Socioeconomic Status; poverty, unemployment, educational attainment, health insurance, and housing cost burden), Theme 2 (Household Characteristics; older adults, children, disability, single-parent households, and English-language proficiency), Theme 3 (Racial and Ethnic Minority Status), and Theme 4 (Housing Type and Transportation; multi-unit housing, mobile homes, crowding, vehicle access, and group quarters). Theme-specific percentile rankings were entered directly into the regression models. The Overall SVI score and individual component variables were not analyzed separately. Rural-urban classification was based on the 2023 U.S. Department of Agriculture Rural-Urban Continuum Codes. These codes distinguish metropolitan counties by metropolitan-area population size and non-metropolitan counties by degree of urbanization and adjacency to a metropolitan area [22]. All datasets were linked using five-digit county Federal Information Processing Standards (FIPS) codes.

### Study population and temporal alignment

Counties were included when complete data were available for the outcome and all predictors. All 95 Tennessee counties met the inclusion criteria. The sources covered different periods: radon testing during 2008-2017, SVI based on 2016-2020 ACS estimates, late-stage lung and bronchus cancer incidence during 2018-2022, and smoking prevalence from the PLACES 2025 release. Radon was treated as a county-level indicator of earlier residential environmental conditions rather than individual exposure history. SVI represented the social context overlapping the beginning of the incidence interval. These temporally mismatched data sources may introduce exposure misclassification; therefore, results were interpreted as county-level associations without causal inference.

### Spatial data processing and definition of the spatial outcome

County boundaries were obtained from a U.S. Census Bureau TIGER/Line file and joined by FIPS code [23]. Spatial analyses were conducted at the county polygon level, with each of Tennessee’s 95 counties representing one areal observation. The spatial outcome was the county-specific AAIR of late-stage invasive lung and bronchus cancer. Before constructing spatial relationships, the county polygon layer was transformed to the NAD83 / Conus Albers projected coordinate reference system (EPSG:5070), a projected coordinate system with coordinates measured in meters and is intended for data analysis and small-scale data presentation across the contiguous United States.

Spatial relationships among county polygons were defined using a first-order Queen contiguity structure [24]. Under this specification, two counties were considered neighbors when their polygons shared either a common boundary segment or a vertex. The neighbor structure was converted to a row-standardized spatial weights matrix, such that the weights assigned to all neighbors of a given county summed to one.

### Spatial autocorrelation and local cluster analyses

Global spatial autocorrelation in county-level AAIRs was evaluated using Global Moran’s I based on first-order Queen contiguity row-standardized spatial weights. Statistical significance was assessed using conditional randomization with 9,999 Monte Carlo permutations and two-sided permutation inference. A statistically significant positive Moran’s I indicated spatial clustering of similar AAIR values, whereas values near zero indicated spatial randomness [25]. Local spatial clustering was evaluated using Local Moran’s I within the Local Indicators of Spatial Association (LISA) framework [26]. Local Moran’s I statistics were calculated using conditional randomization with 9,999 Monte Carlo permutations and two-sided permutation inference.

For each county, the AAIR was compared with the spatial lag of the incidence rate, defined as the row-weighted mean incidence rate among first-order Queen-contiguous neighboring counties. Counties with statistically significant Local Moran’s I values were classified relative to the statewide mean as High-High clusters, Low-Low clusters, High-Low spatial outliers, or Low-High spatial outliers.

Getis-Ord Gi* analysis was used as a complementary local clustering method to identify statistically significant concentrations of counties with high or low AAIR of invasive lung and bronchus cancer. Because Gi* includes the focal spatial unit in its local neighborhood, each county was added to its own Queen-contiguity neighbor set before row-standardized weights were constructed. Gi* statistics were estimated using conditional randomization with 9,999 Monte Carlo permutations and two-sided inference. Counties with positive Gi* statistics and statistically significant permutation p-values were classified as hotspots, whereas counties with negative significant Gi* statistics as cold spots. All remaining counties were classified as not significant [27,28]. Statistical significance was assessed at alpha = 0.05.

A county-level consensus map was created from the Local Moran’s I and Getis-Ord Gi* results to identify spatial clusters supported by both methods. Counties classified as High-High by Local Moran’s I and as hotspots by Getis-Ord Gi* were designated Both Hot, whereas counties classified as Low-Low by Local Moran’s I and as cold spots by Getis-Ord Gi* were designated Both Cold. Counties with any other significant classification under one or both methods were classified as Disagreement, and counties not significant under either method were classified as Neither. Agreement between Local Moran’s I and Getis-Ord Gi* classifications was quantified using Cohen’s kappa coefficient.

### Multivariable regression analysis

#### Weighted least squares regression

The county-level associations of AAIR with smoking prevalence, median indoor radon concentration, the four SVI theme-specific percentile rankings, and rural-urban classification were assessed using a weighted least squares regression (WLS) model.

The WLS model was specified as:

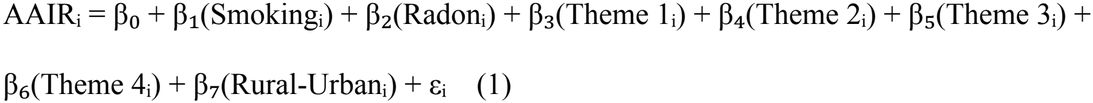

Inverse-variance observation weights were derived from the reported 95% confidence limits:

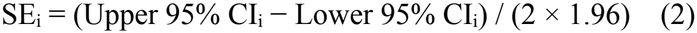

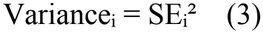

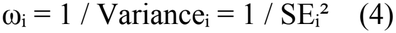

The observation weight ωᵢ assigned greater influence on counties with more precise incidence estimates (i.e., smaller variances and narrower confidence intervals). Pairwise Pearson correlations and variance inflation factors assessed multicollinearity; using prespecified thresholds, values above 5 indicated potential concern and values above 10 severe multicollinearities.

#### Weighted spatial error model

Residual spatial autocorrelation after WLS was evaluated using Global Moran’s I. Because spatial dependence remained, a weighted spatial error model (SEM) was fitted using the same outcome, predictors, and inverse-variance observation weights. The model additionally incorporated the row-standardized first-order Queen contiguity spatial weights matrix. The two weighting structures served different purposes: inverse-variance weights represented outcome precision, whereas the Queen matrix represented geographic dependence.

The SEM was specified as:

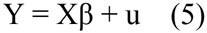

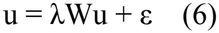

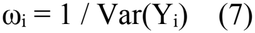

Here, Y is the vector of county-level AAIR values; X is the predictor matrix; β is the vector of regression coefficients; u is the spatially structured error term; W is the row-standardized first-order Queen contiguity matrix; λ is the spatial error coefficient; ε is the independent error term; and ωᵢ is the county-specific inverse-variance observation weight.

Model fit was compared using the Akaike Information Criterion (AIC), log-likelihood, residual variance (σ^2), and the spatial error parameter (λ). Residual spatial autocorrelation was evaluated with Global Moran’s I and using the same spatial weights matrix. Global Moran’s I of SEM residuals was used to assess remaining spatial autocorrelation. Moran’s I for the WLS and SEM residuals was calculated on inverse-variance-weighted residuals (the square root of each county’s weight multiplied by its residual); for the SEM, the spatially filtered error term was used.

Significance was assessed using 9,999 Monte Carlo permutations. County-level SEM residuals (observed minus model-predicted AAIR) were mapped to show their spatial distribution (S2 Fig).

#### Sensitivity analyses

Sensitivity analyses were conducted after the primary analysis to evaluate the robustness of the weighted SEM estimates, with emphasis on smoking prevalence, radon concentration, and SVI Theme 1. These analyses were exploratory and are interpreted as supporting evidence rather than as alternative primary models. To assess the influence of the inverse-variance weights, the SEM was refitted without weights and with weights capped at the 95th percentile of the weight distribution and rescaled to a mean of one. The concentration of weight among counties was summarized using the share of total weight held by the ten highest-weight counties, and the SEM was refitted after excluding the 1, 3, 5, and 10 highest-weight counties. A DuMouchel-Duncan-type test, which compares the weighted regression with an augmented model that adds the unweighted predictors, was used to assess whether weighted and unweighted coefficient estimates differed systematically.

The influence of individual counties was evaluated by leave-one-out analysis, in which the weighted SEM was refitted 95 times, each time omitting one county and reconstructing the Queen-contiguity neighbor structure for the remaining counties. Because smoking prevalence and SVI Theme 1 were strongly correlated, the weighted SEM was also refitted without SVI Theme 1 and without smoking prevalence to examine the stability of the remaining coefficients. Sensitivity to the spatial neighborhood definition was assessed by refitting the weighted SEM using Rook contiguity and symmetrized 4- and 6-nearest-neighbor structures, each row-standardized.

Finally, unweighted ordinary least squares, spatial error, spatial lag, and spatial Durbin models were fitted using the Queen-contiguity weights and compared using AIC to evaluate the choice of spatial specification. Spatial lag and Durbin models were fitted without observation weights, and AIC values were compared only within this unweighted set because likelihoods from weighted and unweighted models are not directly comparable.

### Statistical software

Analyses were conducted in R version 4.6.1 (R Foundation for Statistical Computing, Vienna, Austria) [29] within RStudio version 2026.08.2 (Posit Software, PBC, Boston, Massachusetts, USA) [30]. Spatial data processing and mapping were performed using the sf package; spatial weights and spatial autocorrelation analyses used spdep; spatial error models were fitted using spatialreg; variance inflation factors were calculated using car; and data management and visualization used dplyr and ggplot2. Statistical tests were two-sided unless otherwise specified, with alpha = 0.05.

## Results

### County-level characteristics and variation in lung and bronchus cancer incidence

The analysis included all 95 Tennessee counties. The mean county-level age-adjusted incidence rate (AAIR) of late-stage invasive lung and bronchus cancer was 49.38 cases per 100,000 population per year (standard deviation [SD], 10.89), with county-specific rates ranging from 24.4 to 80.1. Campbell, Decatur, Hancock, Hickman, Trousdale, and Union counties were in the highest mapped AAIR category (64.91–80.10 cases per 100,000 population per year). Counties in this category were distributed across several regions of Tennessee (Fig 1).

**Fig 1.**
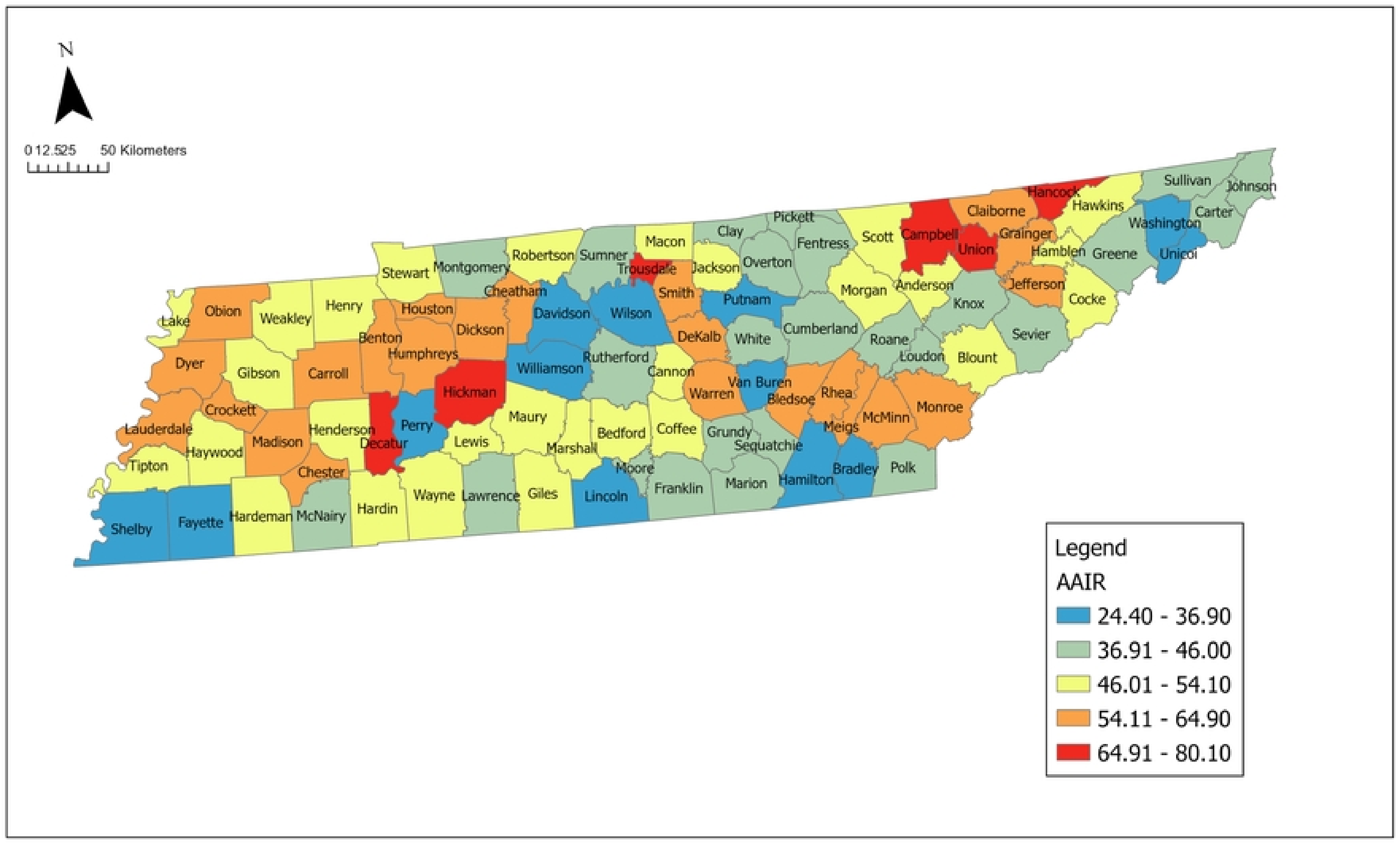
County-level age-adjusted incidence rates of late-stage invasive lung and bronchus cancer in Tennessee, 2018-2022. Of the 95 counties, 51 (53.7%) were classified as rural and 44 (46.3%) as urban. Mean county-level current cigarette smoking prevalence was 20.69% (SD, 3.13; range, 10.1%–29.9%), and mean county-level median pre-mitigation indoor radon concentration was 2.26 pCi/L (SD, 0.98; range, 0.7-4.7 pCi/L). The four Social Vulnerability Index (SVI) theme-specific percentile rankings ranged from 0 to 1. Descriptive statistics for the continuous explanatory variables are presented in Table 1.

**Table 1.** Descriptive statistics for county-level explanatory variables included in the weighted regression models of late-stage invasive lung and bronchus cancer incidence in Tennessee.

| **Variable** | **Mean** | **SD** | **Median** | **Q1** | **Q3** | **Minimum** | **Maximum** |
|---|---|---|---|---|---|---|---|
| Current cigarette smoking prevalence, % | 20.69 | 3.13 | 21.00 | 19.00 | 22.55 | 10.10 | 29.90 |
| Median pre-mitigation indoor radon concentration, pCi/L | 2.26 | 0.98 | 2.00 | 1.60 | 2.85 | 0.70 | 4.70 |
| SVI Theme 1: Socioeconomic status | 0.50 | 0.29 | 0.50 | 0.24 | 0.75 | 0.00 | 1.00 |
| SVI Theme 2: Household composition and disability | 0.50 | 0.29 | 0.49 | 0.24 | 0.74 | 0.00 | 1.00 |
| SVI Theme 3: Racial and ethnic minority status and language | 0.50 | 0.29 | 0.50 | 0.24 | 0.74 | 0.00 | 1.00 |
| SVI Theme 4: Housing type and transportation | 0.50 | 0.29 | 0.50 | 0.25 | 0.75 | 0.00 | 1.00 |

pCi/L, picocuries per liter; SD, standard deviation; SVI, Social Vulnerability Index. SVI theme-specific percentile rankings range from 0 to 1, with higher values indicating greater relative vulnerability.

### Global and local spatial clustering of AAIR

Global Moran’s I indicated significant positive spatial autocorrelation in county-level AAIRs of late-stage invasive lung and bronchus cancer (Moran’s I = 0.188, z = 3.09, permutation p = 0.006), indicating that counties with similar incidence rates were more geographically clustered than expected under spatial randomness.

Local Moran’s I identified four High-High clusters, three Low-Low clusters, four High-Low spatial outliers, and one Low-High spatial outlier. Campbell, Claiborne, Grainger, and Union counties were classified as High-High clusters, whereas Carter, Davidson, and Franklin counties were classified as Low-Low clusters. Bledsoe, Cheatham, Marion, and Marshall counties were classified as High-Low spatial outliers, and Perry County was classified as a Low-High spatial outlier (Fig 2).

**Fig 2.**
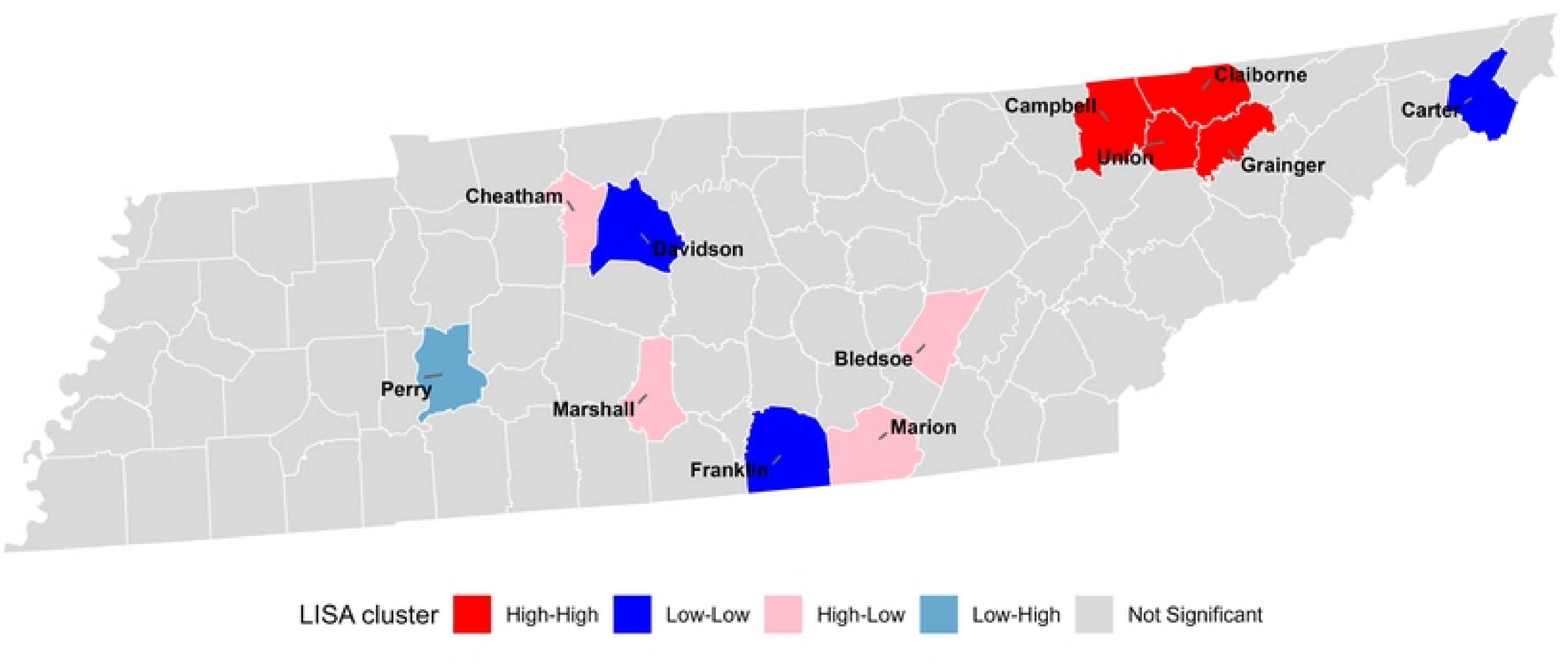
Local Moran’s I clusters of age-adjusted invasive late-stage lung and bronchus cancer incidence across Tennessee counties, 2018-2022. Local spatial associations were evaluated using a row-standardized first-order Queen contiguity spatial weights matrix. High-High counties had AAIRs above the statewide mean and were surrounded by counties with similarly elevated rates. Low-Low counties had AAIRs below the statewide mean and were surrounded by counties with similarly low rates. High-Low counties had above-average AAIRs and were surrounded by counties with below-average rates, whereas Low-High counties had below-average AAIRs and were surrounded by counties with above-average rates. Gray counties showed no statistically significant local spatial association at p < 0.05. AAIR denotes age-adjusted incidence rate, expressed as cases per 100,000 population per year and age-adjusted to the 2000 U.S. standard population.

Getis-Ord Gi* analysis identified six hotspot counties: Campbell, Claiborne, Grainger, Hancock, Perry, and Union, and seven cold-spot counties: Bledsoe, Carter, Cheatham, Davidson, Marion, Marshall, and Rutherford (Fig 3).

**Fig 3.**
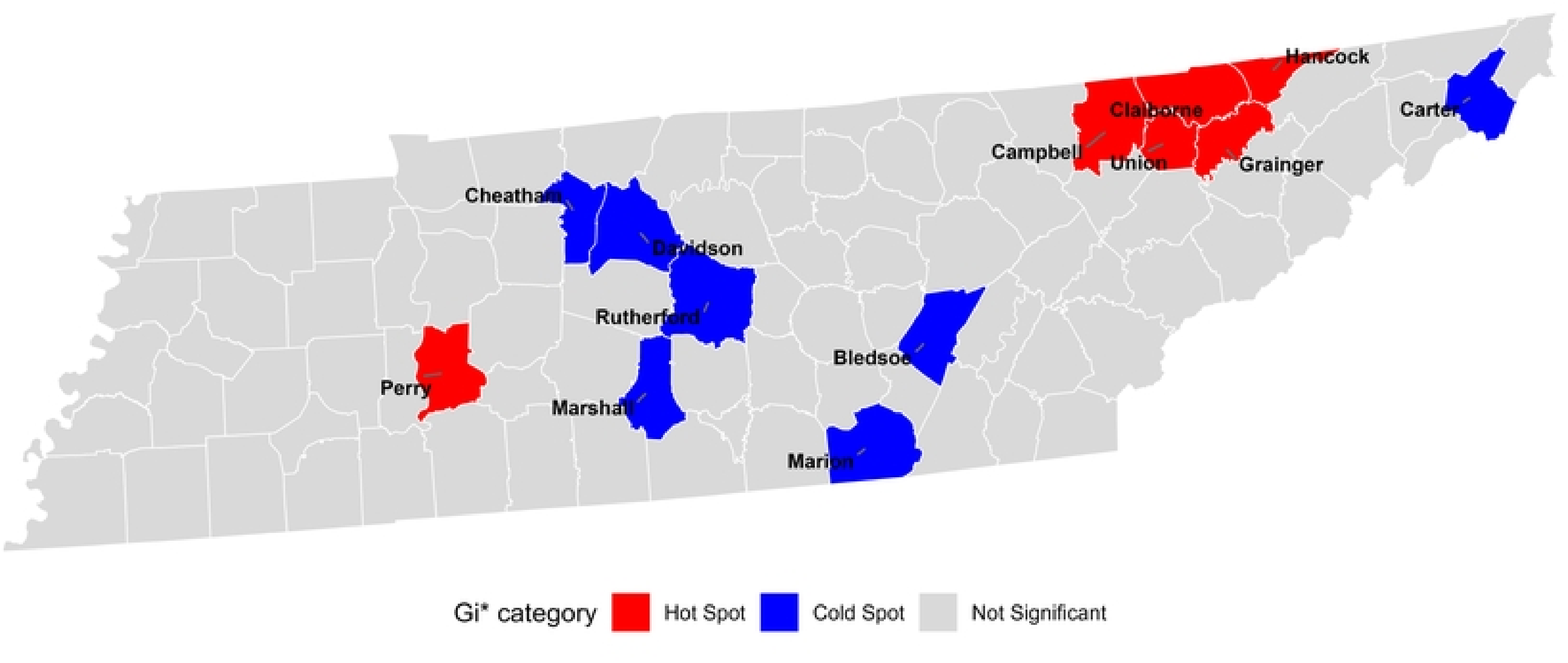
Getis-Ord Gi* hotspots and cold spots of age-adjusted late-stage invasive lung and bronchus cancer incidence across Tennessee counties, 2018-2022. Getis-Ord Gi* statistics were calculated using a row-standardized, first-order Queen contiguity spatial weights matrix that included each focal county in its own neighborhood. Statistical significance was assessed using two-sided inference from 9,999 Monte Carlo permutations at alpha = 0.05. Red counties represent statistically significant concentrations of elevated age-adjusted incidence rates, blue counties represent statistically significant concentrations of lower incidence rates, and gray counties were not statistically significant. AAIR denotes age-adjusted incidence rate, expressed as cases per 100,000 population per year and age-adjusted to the 2000 U.S. standard population.

Comparison of the two local spatial methods showed moderate agreement (Cohen’s κ = 0.57, p < 0.001). Campbell, Claiborne, Grainger, and Union counties were classified as both High-High clusters by Local Moran’s I and hotspots by Getis-Ord Gi*. Carter and Davidson counties were classified as both Low-Low clusters and cold spots. Eight counties had a significant classification under at least one method without concordant High-High/hotspot or Low-Low/cold-spot classification, whereas 81 counties had no statistically significant local classification under either method (Fig 4).

**Fig 4.**
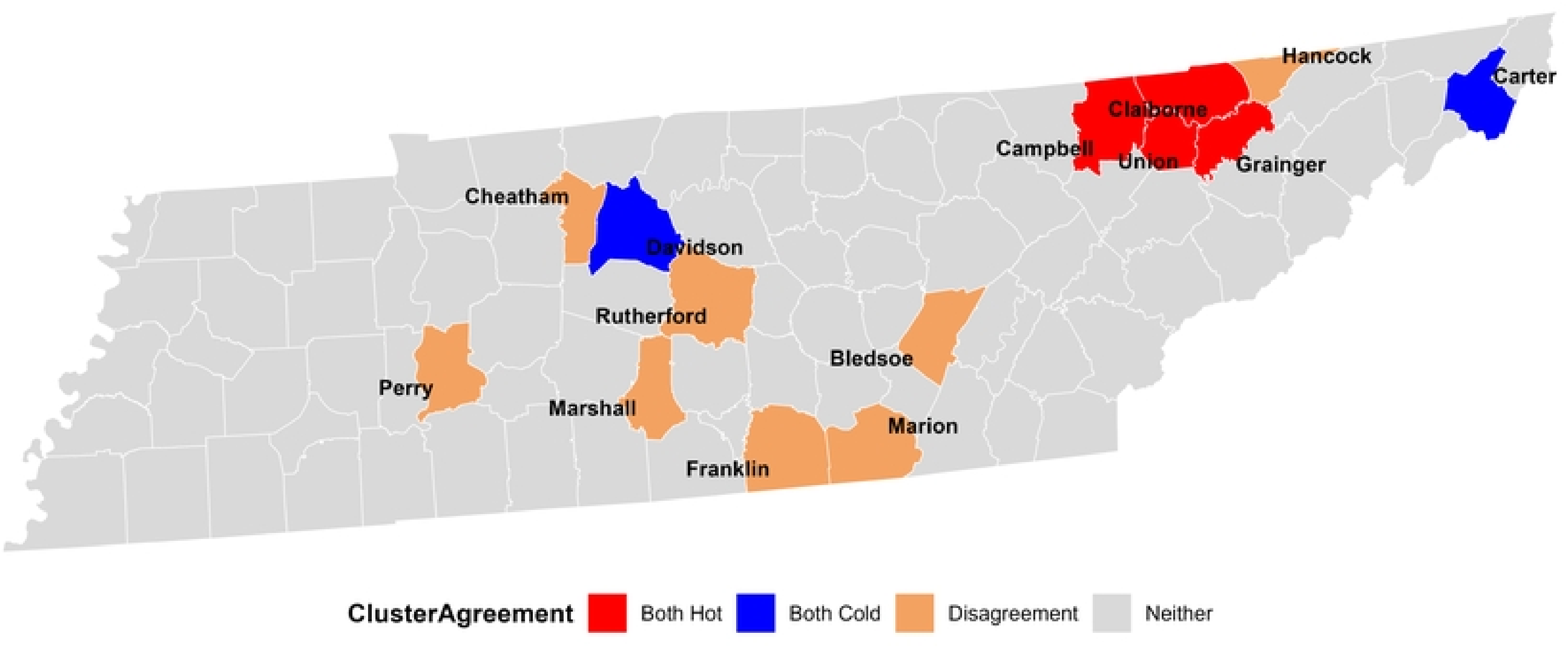
Agreement between Local Moran’s I and Getis-Ord Gi* classifications. Counties classified as High-High by Local Moran’s I and as hotspots by Getis-Ord Gi* are shown in red (Both Hot); counties classified as Low-Low by Local Moran’s I and as cold spots by Getis-Ord Gi* are shown in blue (Both Cold). Counties with any other significant classification under one or both methods are shown in orange (Disagreement), including spatial outliers. Counties with no statistically significant local classification under either method are shown in gray (Neither). Labels identify concordant high- and low-incidence counties and counties with discordant classifications. The reported agreement was moderate (κ = 0.57, p < 0.001).

### Correlations and multicollinearity assessment

Before multivariable modeling pairwise Pearson correlations were examined among the continuous explanatory variables. The strongest correlation was between current cigarette smoking prevalence and SVI Theme 1 (Socioeconomic Status) (r = 0.75, p < 0.001). Significant positive correlations were also observed between SVI Themes 1 and 4 (r = 0.49, p < 0.001), SVI Themes 1 and 2 (r = 0.31, p = 0.002), SVI Theme 4 and smoking prevalence (r = 0.29, p = 0.004), and SVI Themes 2 and 3 (r = 0.26, p = 0.012). Smoking prevalence was negatively correlated with SVI Theme 3 (r = −0.43, p < 0.001), as was radon concentration (r = −0.36, p < 0.001). Other pairwise correlations were weak and not statistically significant (S1 Fig).

Variance inflation factors (VIFs) ranged from 1.25 to 4.09. The highest VIF was observed for smoking prevalence (4.09), followed by SVI Theme 1 (3.19) and SVI Theme 3 (2.28). Although these values were below the prespecified threshold of 5, the strong correlation between smoking prevalence and SVI Theme 1 indicated substantial shared information between these predictors and was considered when interpreting their mutually adjusted coefficients.

### Inverse-variance weighted regression and spatial error model

In the inverse-variance weighted least squares (WLS) model, higher county-level smoking prevalence was positively associated with late-stage AAIR (β = 3.08, 95% CI, 2.00–4.17; p < 0.001), as was higher median pre-mitigation indoor radon concentration (β = 2.44, 95% CI, 0.61–4.26; p = 0.009). In contrast, higher SVI Theme 1 socioeconomic vulnerability was inversely associated with late-stage AAIR (β = −17.19, 95% CI, −30.04 to −4.35; p = 0.009). Weighted residuals from the WLS model exhibited significant positive spatial autocorrelation (Moran’s I = 0.256, permutation p = 0.0001; 9,999 permutations), indicating that geographic dependence remained after adjustment for the included explanatory variables. An inverse-variance weighted spatial error model (SEM) was therefore fitted using the same outcome and explanatory variables.

The SEM had a lower AIC than the WLS model (678.46 vs 699.68) and a higher log-likelihood (−329.23 vs −340.84). The spatial error parameter was positive and statistically significant (λ = 0.567, SE = 0.104; p < 0.001), indicating spatial structure in the unexplained component of the model. After fitting the SEM, no statistically significant residual spatial autocorrelation was detected under the specified first-order Queen-contiguity weights (Moran’s I of the weighted, spatially filtered SEM residuals = −0.049, permutation p = 0.714; 9,999 permutations; S2 Fig). In the SEM, smoking prevalence remained positively associated with late-stage AAIR (β = 3.34, 95% CI, 2.48–4.19; p < 0.001). Holding the other model covariates constant, a 1-percentage-point higher county-level smoking prevalence was associated with an estimated 3.34 additional late-stage cases per 100,000 population per year.

Median pre-mitigation indoor radon concentration was also positively associated with late-stage AAIR (β = 2.38, 95% CI, 0.77–3.98; p = 0.004). A 1-pCi/L higher county-level median radon concentration was associated with an estimated 2.38 additional late-stage cases per 100,000 population per year, conditional on the other variables in the model.

SVI Theme 1 showed an inverse conditional association with late-stage AAIR (β = −11.10, 95% CI, −20.44 to −1.76; p = 0.020). Because SVI Theme 1 ranges from 0 to 1, this coefficient represents the estimated difference across the full percentile-ranking scale after adjustment for smoking prevalence, radon concentration, the other SVI themes, rural-urban status, and spatially structured error. Given the strong correlation between smoking prevalence and SVI Theme 1, this coefficient should be interpreted as a mutually adjusted conditional association rather than as the overall association between socioeconomic vulnerability and late-stage lung cancer incidence.

SVI Theme 2 (β = 0.75, p = 0.808), Theme 3 (β = 6.57, p = 0.282), Theme 4 (β = 0.25, p = 0.952), and urban versus rural status (β = 2.85, p = 0.117) were not statistically significantly associated with late-stage AAIR in the SEM (Table 2).

**Table 2.** Inverse-variance weighted spatial error model of county-level age-adjusted late-stage invasive lung and bronchus cancer incidence in Tennessee.

| **Term** | **Estimate** | **SE** | **z statistic** | **p value** | **95% CI** |
|---|---|---|---|---|---|
| Intercept | -24.63 | 8.30 | -2.97 | 0.003 | -40.91 to -8.36 |
| Radon | 2.38 | 0.82 | 2.91 | 0.004 | 0.77 to 3.98 |
| Smoking prevalence | 3.34 | 0.43 | 7.68 | <0.001 | 2.48 to 4.19 |
| RPL_THEME1 | -11.10 | 4.77 | -2.33 | 0.020 | -20.44 to -1.76 |
| RPL_THEME2 | 0.75 | 3.09 | 0.24 | 0.808 | -5.31 to 6.81 |
| RPL_THEME3 | 6.57 | 6.10 | 1.08 | 0.282 | -5.39 to 18.53 |
| RPL_THEME4 | 0.25 | 4.14 | 0.06 | 0.952 | -7.86 to 8.35 |
| Urban (vs rural) | 2.85 | 1.82 | 1.57 | 0.117 | -0.71 to 6.41 |

Model diagnostics. N = 95; log-likelihood = -329.23; AIC = 678.46; spatial error parameter λ = 0.567 (SE = 0.104, p < 0.001). Residual Moran’s I = -0.049 (permutation p = 0.714; weighted, spatially filtered SEM residuals; 9,999 permutations), indicating no statistically significant residual spatial autocorrelation (S2 Fig).

Estimates are unstandardized regression coefficients. CI, confidence interval; SE, standard error; SEM, Spatial Error Model. RPL_THEME1-4 denote the four CDC/ATSDR Social Vulnerability Index themes. Rural counties were the reference category for rural-urban status. Smoking prevalence was modeled per 1-percentage-point increase, radon concentration per 1-pCi/L increase, and SVI theme scores ranged from 0 to 1. Values are rounded for publication; p < 0.001 is reported for very small p values.

### Sensitivity analyses

Smoking prevalence and radon concentration remained positively associated with late-stage AAIR across all sensitivity analyses, whereas the SVI Theme 1 estimate was not stable (Table 3). Inverse-variance weights were concentrated in a small number of large counties: Shelby County held approximately 15% of the total weight, and the ten highest-weight counties (Shelby, Davidson, Hamilton, Knox, Williamson, Rutherford, Sumner, Sullivan, Washington, and Wilson) together held approximately 56%. A DuMouchel-Duncan-type test indicated that weighted and unweighted coefficient estimates differed (F = 3.31 on 7 and 80 degrees of freedom, p = 0.004).

**Table 3.** Sensitivity of spatial error model coefficients for smoking prevalence, radon concentration, and SVI Theme 1 to weighting, county exclusion, model specification, and spatial weights.

| **Specification** | **Smoking prevalence** | **Radon** | **SVI Theme 1** |
|---|---|---|---|
| Primary weighted SEM | 3.34 | 2.38 | −11.10 |
| Unweighted SEM | 2.19 | 2.46 | 0.09 |
| Capped weights (95th percentile) | 3.20 | 2.12 | −8.85 |
| Excluding highest-weight county (n = 1) | 3.14 | 1.89 | −5.99 |
| Excluding 3 highest-weight counties | 3.25 | 1.91 | −7.01 |
| Excluding 5 highest-weight counties | 2.59 | 1.86 | −4.32 |
| Excluding 10 highest-weight counties | 2.50 | 2.76 | −2.17 |
| Leave-one-out range (95 refits) | 2.54 to 3.67 | 1.89 to 2.79 | −17.20 to −5.99 |
| Without SVI Theme 1 | 2.66 | 2.28 | Not included |
| Without smoking prevalence | Not included | 1.63 | 12.36 |
| Rook contiguity | 3.34 | 2.38 | −11.10 |
| 4-nearest-neighbor weights | 3.22 | 2.85 | −12.85 |
| 6-nearest-neighbor weights | 3.55 | 2.75 | −16.11 |

Values are unstandardized coefficients from spatial error models fitted with inverse-variance weights and first-order Queen contiguity unless otherwise specified. Smoking prevalence is per 1-percentage-point increase, radon per 1-pCi/L increase, and SVI Theme 1 across its full 0 to 1 range. Models excluding counties, omitting a variable, or using alternative spatial weights retained all other covariates.

In the unweighted SEM, the smoking coefficient was smaller (2.19) and the radon coefficient was similar (2.46) to the weighted estimates, whereas the SVI Theme 1 coefficient was approximately zero (0.09) compared with −11.10 in the weighted SEM. Capping weights at the 95th percentile produced intermediate estimates (smoking 3.20, radon 2.12, Theme 1 −8.85). Excluding the highest-weight counties progressively attenuated the Theme 1 coefficient, from −5.99 after excluding Shelby County to −2.17 after excluding the ten highest-weight counties, while the smoking (2.50 to 3.25) and radon (1.86 to 2.76) coefficients remained positive.

In the 95 leave-one-out refits, smoking coefficients ranged from 2.54 to 3.67, radon coefficients from 1.89 to 2.79, and SVI Theme 1 coefficients from −17.20 to −5.99. The Theme 1 coefficient remained negative in every refit, but its magnitude was most affected by omitting Shelby (−5.99), Tipton (−6.16), Williamson (−6.82), or Rutherford (−8.80) counties. The Theme 1 estimate also depended on the presence of smoking prevalence in the model: it changed to +12.36 when smoking prevalence was removed. Removing Theme 1 changed the smoking coefficient from 3.34 to 2.66 and the radon coefficient from 2.38 to 2.28, and removing smoking prevalence worsened model fit substantially (AIC 719.94 compared with 678.46 for the primary model and 681.73 without Theme 1).

Rook contiguity produced results identical to those from Queen contiguity. With 4- and 6-nearest-neighbor weights, the smoking (3.22 and 3.55) and radon (2.85 and 2.75) coefficients remained positive, and the Theme 1 coefficients were −12.85 and −16.11, respectively; AIC was higher than under Queen contiguity (682.32 and 684.00 compared with 678.46). Among unweighted models, the spatial Durbin (AIC 708.95), spatial error (709.26), and spatial lag (713.07) models all fitted better than ordinary least squares (717.03), and the spatial error and spatial Durbin models were essentially equivalent.

Values are unstandardized coefficients from spatial error models fitted with inverse-variance weights and first-order Queen contiguity unless otherwise specified. Smoking prevalence is per 1-percentage-point increase, radon per 1-pCi/L increase, and SVI Theme 1 across its full 0 to 1 range. Models excluding counties, omitting a variable, or using alternative spatial weights retained all other covariates.

## Discussion

In this county-level spatial epidemiologic analysis, the incidence of late-stage invasive lung and bronchus cancer varied across Tennessee and exhibited significant geographic clustering. Higher county-level cigarette smoking prevalence and median pre-mitigation indoor radon concentration were positively associated with late-stage AAIR after adjustment for social vulnerability, rural-urban status, and spatial dependence, and both associations were robust across sensitivity analyses of weighting, spatial weights, and county exclusion. SVI Theme 1 (Socioeconomic Status) showed an inverse conditional association in the primary weighted model, but this association was not robust: it depended on inverse-variance weighting, overlapped with smoking prevalence, and was influenced by a small number of high-weight urban counties. SVI Themes 2-4 and rural-urban status were not statistically significant.

The mean county-level AAIR of late-stage invasive lung and bronchus cancer was 49.38 cases per 100,000 population per year, with rates ranging from 24.4 to 80.1. This variation demonstrates geographic heterogeneity in the population burden of late-stage lung and bronchus cancer across Tennessee. Such variation may reflect differences in established risk factors, particularly cigarette smoking, as well as environmental exposures, socioeconomic conditions, rurality, access to preventive and healthcare services, and factors influencing stage at diagnosis [31,32]. Importantly, 49.38 represents the arithmetic mean of the 95 county-specific AAIRs rather than a population-weighted statewide incidence rate. It therefore should not be directly compared numerically with statewide or national incidence estimates, particularly estimates that include lung and bronchus cancers diagnosed at all stages [2, 33]. Differences in outcome definition, geographic aggregation, study period, and surveillance source further limit such comparisons. Nevertheless, these external rates provide general context for Tennessee’s elevated lung cancer burden, while the current analysis specifically demonstrates that late-stage incidence varies substantially among Tennessee counties. Although lung cancer incidence has declined nationally in recent years, substantial geographic variation persists across the United States [34].

Global Moran’s I provided evidence that counties with similar late-stage AAIRs were geographically clustered. Local Moran’s I and Getis-Ord Gi* provided complementary descriptions of geographic variation in late-stage lung and bronchus cancer incidence, consistent with their use in spatial cancer analyses [35].

The local analyses further identified specific areas contributing to this pattern. Campbell, Claiborne, Grainger, and Union counties were consistently identified as areas of elevated incidence by both Local Moran’s I and Getis-Ord Gi*, whereas Carter and Davidson counties were consistently identified as areas of lower incidence. These concordant classifications indicate consistency across two related but conceptually distinct local spatial statistics.

Local Moran’s I and Getis-Ord Gi* disagreed for some counties, which is expected because the two statistics capture different aspects of local spatial patterning [36]. Local Moran’s I evaluates the relationship between the value in a focal county and values in neighboring counties and can identify both clusters and spatial outliers. Getis-Ord Gi*, in contrast, evaluates local concentrations of relatively high or low values. Perry County illustrates this distinction: it was classified as a Low-High spatial outlier by Local Moran’s I but as part of a hotspot by Getis-Ord Gi*. These findings are not contradictory because a county may have a lower value than its immediate neighboring context while still being located within a broader concentration of elevated values. Accordingly, the local analyses are best interpreted as complementary descriptions of spatial structure rather than competing tests of the same phenomenon [37]. The positive association between county-level smoking prevalence and late-stage AAIR was strong and consistent across the WLS and SEM analyses. In the final SEM, each 1-percentage-point higher smoking prevalence was associated with an estimated 3.34 additional late-stage cases per 100,000 population per year, conditional on the other model covariates. Cigarette smoking is an established cause of lung cancer, and the direction of the observed ecological association is therefore consistent with existing evidence [38,39]. Nevertheless, the present coefficient represents a county-level association and should not be interpreted as an individual-level risk estimate.

Median pre-mitigation indoor radon concentration was also positively associated with late-stage AAIR. In the SEM, each 1-pCi/L higher county-level median radon concentration was associated with an estimated 2.38 additional late-stage cases per 100,000 population per year after adjustment for the other included variables. This direction is consistent with the established relationship between residential radon exposure and lung cancer risk. However, the county-level radon measure represents the median concentration among tested buildings during 2008–2017 and does not measure individual cumulative exposure, residential history, or the exposure experienced by individual cancer cases. The coefficient should therefore be interpreted as an ecological association between county-level radon conditions and late-stage lung cancer incidence.

The inverse association between SVI Theme 1 and late-stage AAIR is not robust and should not be read as evidence that socioeconomic vulnerability is protective. Greater socioeconomic disadvantage has generally been associated with greater lung cancer burden in previous research [40], yet the present multivariable model produced an inverse coefficient after simultaneous adjustment for smoking prevalence, radon concentration, the other SVI themes, rural-urban status, and spatial dependence. The coefficient was attenuated from −17.19 in the WLS model to −11.10 in the SEM but remained statistically significant. Sensitivity analyses (Table 3) showed two sources of instability. First, the estimate depended on the weights: it was approximately zero (0.09) in the unweighted SEM and was attenuated progressively when the highest-weight counties were excluded, from −5.99 after excluding Shelby County to −2.17 after excluding the ten highest-weight counties. These counties, which include Shelby, Davidson, Hamilton, and Knox, are large and largely urban, and together held approximately 56% of the total inverse-variance weight. In leave-one-out analyses the coefficient remained negative but ranged from - 17.20 to −5.99. Second, the estimate depended on smoking prevalence, with which Theme 1 was strongly correlated: when smoking prevalence was removed from the model, the Theme 1 coefficient became positive (+12.36). Although all VIFs were below the prespecified threshold of 5, VIF values below a conventional threshold do not demonstrate that mutually adjusted coefficients are insensitive to correlated predictors. The negative coefficient therefore represents the association with the component of socioeconomic vulnerability remaining after adjustment for smoking and the other covariates, shaped by a small number of high-weight counties, rather than the overall relationship between socioeconomic disadvantage and late-stage lung cancer incidence. In contrast, the smoking and radon coefficients remained positive in every sensitivity analysis.

Three explanations remain. First, the weights: they concentrated influence in a small number of large, largely urban counties that combine high socioeconomic vulnerability with comparatively low late-stage incidence, and the Theme 1 coefficient was close to zero when weights were not applied. Second, overlap with smoking: Theme 1 was strongly correlated with smoking (r = 0.75), and the coefficient changed sign when smoking was removed from the model, which is consistent with a suppression effect arising from two overlapping predictors rather than with an independent protective association. Third, differences in population composition or case ascertainment between urban and rural counties, temporal mismatch among data sources, and unmeasured county-level characteristics could also contribute. The present analysis cannot distinguish among these possibilities. Consequently, the inverse Theme 1 association should be regarded as an unstable adjusted ecological finding requiring further evaluation rather than evidence of a protective socioeconomic effect.

Rural-urban status was not statistically significantly associated with late-stage AAIR after adjustment for the other explanatory variables and spatial dependence. This finding does not demonstrate an absence of rural-urban disparities in lung cancer burden. Rather, it indicates that the binary rural-urban classification did not provide statistically significant additional explanatory information in the specified multivariable model. Rurality may encompass multiple dimensions, including healthcare access, socioeconomic conditions, smoking patterns, environmental exposures, and population structure, that are not fully represented by a binary county classification.

An important consideration in interpreting these findings is the distinction between the incidence of late-stage disease and the proportion of lung cancers diagnosed at late stage. The outcome in this study was the population-based AAIR of regional- or distant-stage invasive lung and bronchus cancer. Consequently, a county may have a high late-stage incidence rate because it has a high underlying occurrence of lung cancer, a high probability of cancers being diagnosed at late stage, or some combination of these processes. The present analysis cannot separate these components.

This distinction is particularly important when interpreting the smoking and radon findings. Their positive associations with late-stage AAIR should not be interpreted as evidence that smoking or radon exposure specifically increases the probability that an existing lung cancer will be diagnosed at a later stage. Both are established determinants of lung cancer occurrence, and higher overall lung cancer incidence can consequently contribute to a higher population incidence of late-stage disease. Similarly, although screening availability, healthcare access, and diagnostic pathways could influence stage at diagnosis, these factors were not directly evaluated in the present study. Analyses of the proportion or probability of late-stage diagnosis among incident lung cancer cases would be required to address determinants of stage at diagnosis more directly.

The spatial error model provided additional evidence that geographic dependence was relevant to the county-level data. Significant residual spatial autocorrelation remained after WLS modeling, indicating that neighboring counties retained similar unexplained outcome values. In the SEM, the spatial error parameter was significant (λ = 0.567, p < 0.001), and model fit improved relative to WLS based on AIC. After fitting the SEM, residual Moran’s I was not statistically significant (Moran’s I = −0.049, permutation p = 0.714). This result indicates that no remaining residual spatial autocorrelation was detected under the specified first-order Queen-contiguity weights; The combination of improved model fit, significant λ, and absence of detectable residual spatial autocorrelation supports accounting for spatially structured errors in this analysis.

This study has several strengths. It covered all 95 Tennessee counties using registry-based incidence data, accounted explicitly for differences in the precision of county rates through inverse-variance weighting, and modeled spatial dependence rather than assuming independent observations. Extensive sensitivity analyses also distinguished associations that were stable, namely smoking and radon, from one that was not, SVI Theme 1. In practical terms, the consistent smoking and radon associations, together with the counties identified as high-incidence clusters and hot spots by both methods (Campbell, Claiborne, Grainger, and Union), suggest where tobacco-control and radon testing and mitigation efforts could be prioritized, although these ecological findings should guide hypotheses and resource targeting rather than individual-level conclusions.

Several limitations should be considered. First, this was an ecological analysis, and associations observed among county-level measures cannot be assumed to represent individual-level relationships or causal effects. County-level aggregation also obscures potentially important within-county heterogeneity in smoking, radon exposure, socioeconomic conditions, healthcare access, and cancer burden. Second, the data sources were not temporally aligned. Radon measurements represented tested buildings during 2008–2017, SVI measures were based on 2016-2020 American Community Survey estimates, and cancer incidence represented the study outcome period. Smoking prevalence was obtained from the PLACES 2025 release; the release year should not be interpreted as the individual exposure year represented by the underlying modeled estimates. These differences may introduce exposure misclassification and limit temporal interpretation of the observed associations. Third, the radon measure summarized pre-mitigation concentrations among tested buildings and may not represent the distribution of residential radon exposure among all residents within a county. Neither the radon measure nor the current county-level smoking prevalence reconstructs individual cumulative exposure histories. Occupational exposures, residential mobility, lung cancer screening, diagnostic access, and other potentially relevant determinants were not included and may contribute to residual confounding. Fourth, the strong correlation between smoking prevalence and SVI Theme 1 (r = 0.75) complicates interpretation of their mutually adjusted coefficients. Although conventional VIF thresholds did not indicate severe multicollinearity, sensitivity analyses showed that the inverse Theme 1 association was not robust: it depended on the inverse-variance weights (approximately zero in the unweighted SEM), on the inclusion of smoking prevalence (positive when smoking was removed), and on a small number of high-weight, largely urban counties such as Shelby and Davidson (attenuated progressively as the highest-weight counties were excluded). The weights, derived from confidence intervals assumed to be symmetric, concentrated a large share of the total weight in these counties. The Theme 1 coefficient should therefore not be interpreted substantively.

Fifth, cluster locations are conditional on the specified first-order Queen-contiguity neighborhood structure. Rook contiguity and 4- and 6-nearest-neighbor spatial weights were used as sensitivity analyses for the regression models, and the smoking and radon associations remained positive under each; however, these alternatives were not applied to the local cluster statistics, and no multiple-testing adjustment was performed for the Local Moran’s I and Getis-Ord Gi* results. The identified local patterns should therefore be interpreted as exploratory. Finally, the nonsignificant residual Moran’s I after SEM fitting indicates that residual spatial autocorrelation was not detected under the specified spatial weights. It does not establish that all spatial dependence, unmeasured spatial confounding, or model misspecification was eliminated.

## Conclusions

Overall, the findings demonstrate geographic variation in the incidence of late-stage invasive lung and bronchus cancer across Tennessee counties. Smoking prevalence and median pre-mitigation indoor radon concentration showed robust positive county-level associations with late-stage AAIR, which remained positive across sensitivity analyses of weighting, spatial weights, county exclusion, and model specification. In contrast, the inverse association with SVI Theme 1 was not robust to inverse-variance weighting, collinearity with smoking prevalence, or the influence of a small number of large urban counties, and it should not be interpreted as evidence that socioeconomic vulnerability is protective. The spatial analyses further identified geographic concentrations of elevated and reduced incidence and demonstrated the importance of accounting for spatial dependence when evaluating county-level cancer patterns. These findings may help identify counties with elevated late-stage lung cancer burden and inform geographically focused tobacco-control and radon testing and mitigation efforts, while further research is needed to distinguish determinants of overall lung cancer occurrence from factors specifically associated with stage at diagnosis.

## Data availability

All data underlying the findings are within the manuscript and its Supporting Information files. The county-level analytic dataset (95 Tennessee counties), containing the late-stage lung and bronchus cancer age-adjusted incidence rates with 95% confidence limits, smoking prevalence, indoor radon concentration, Social Vulnerability Index theme rankings, and rural-urban classification, is provided as S1 Dataset. The underlying source data are publicly available from State Cancer Profiles/SEER*Stat (National Program of Cancer Registries), CDC PLACES, the CDC Environmental Public Health Tracking Network, the CDC/ATSDR Social Vulnerability Index, the USDA Rural-Urban Continuum Codes, and the U.S. Census Bureau TIGER/Line files (references 15-23).

## Data Availability

The data set is available as a supplementary material.

## Acknowledgments

The authors acknowledge the National Cancer Institute’s Surveillance, Epidemiology, and End Results (SEER) Program, the Centers for Disease Control and Prevention (CDC) PLACES program, and the publicly available radon data sources used in this study.

## CRediT authorship contribution statement

C.V.: Conceptualization, methodology, data curation, formal analysis, visualization, writing – original draft. All authors contributed to the interpretation of the findings and writing – review and editing. All authors have read and approved the final version of the manuscript.

## Ethics statement

Ethical approval was not required because this study used only publicly available, aggregated, and de-identified secondary data and did not involve direct interaction with human participants or access to identifiable private information.

## Supporting information

**S1 Dataset.** County-level analytic dataset. Age-adjusted incidence rates of late-stage invasive lung and bronchus cancer with 95% confidence limits, smoking prevalence, indoor radon concentration, Social Vulnerability Index theme rankings, and rural-urban classification for the 95 Tennessee counties.

**S1 Fig.** Pearson correlation matrix among continuous explanatory variables. Values represent Pearson correlation coefficients (r) among indoor radon concentration, smoking prevalence, and Social Vulnerability Index (SVI) theme measures. Positive correlations are shown in red and negative correlations in blue.

**S2 Fig.** Spatial distribution of residuals from the inverse-variance weighted spatial error model. The map shows county-level residuals from the final weighted spatial error model (SEM) of the age-adjusted incidence rate (AAIR) of late-stage invasive lung and bronchus cancer in Tennessee, 2018-2022. Residuals are expressed on the AAIR scale (cases per 100,000 population per year). Red counties had observed rates higher than model-predicted rates, blue counties had observed rates lower than model-predicted rates, and white counties had residuals near zero. The color scale is symmetric around zero. No statistically significant residual spatial autocorrelation was detected (Moran’s I = −0.049, permutation p = 0.714).

